# The YOUNGER Study: Protocol for a Decentralized, Prospective Evaluation of Multimodal Biological Aging Responses

**DOI:** 10.64898/2026.12.23.26371365

**Authors:** Raghav Sehgal, Wenyu Zhou, Abhayjit Saini, Melissa Keinath, Nikolina Lauc, Eric Verdin, Owen Phillips, Paul Coletta, David Furman, Tony Wyss-Coray, Raymond H. Mak, Ryan Smith, Christin Glorioso

## Abstract

**Background:** Biomarkers of biological aging now span DNA methylation (DNAm) clocks, organ-system aging scores, plasma proteomic organ ages, clinical chemistry, cognitive performance, facial appearance, physical function, brain imaging and wearable-derived measures. Most were developed to distinguish individuals from one another or to predict disease and death. Whether they detect change within a person over months, and whether different measures agree when they do, remains largely unknown, even though they are increasingly used as endpoints for interventions.

**Objective:** YOUNGER is a decentralized, prospective cohort study that measures a broad panel of aging biomarkers in the same individuals before and approximately six months after a period of self-selected health and longevity interventions. It asks which measures change beyond their measurement error, whether independent measures agree, and whether change is global or confined to particular organ systems.

**Methods:** Participants complete a baseline battery between September 2026 and 1 February 2027 and repeat it approximately six months later, no later than 1 August 2027. All participants receive blood DNAm profiling (GrimAge version 2, DunedinPACE, OMICmAge and SymphonyAge, which scores 11 physiological systems), a five-task mobile cognitive battery, facial-age estimation, and remote tests of grip strength, sit-to-stand performance and estimated VO_2_ max. DiseaseAge testing, planned for both the standard and Ultra tiers, uses blood biomarkers to estimate biological age in nine physiological systems. An Ultra tier adds two brain MRI scans, whole-blood RNA-sequencing brain age, plasma proteomic organ ages, IgG glycan profiling, two dual-energy X-ray absorptiometry scans and an at-home clinical chemistry panel from Rythm Health. Prespecified analyses estimate within-person change for each measure relative to its minimal detectable change, adjust for regression to the mean, quantify concordance between measures after correcting for unreliability, and describe organ-system response profiles. Associations with intervention categories are observational and hypothesis-generating.

**Discussion:** YOUNGER runs alongside a public biological-aging competition, but its scientific analyses are prespecified here and kept separate from competition rankings. By publishing the protocol before follow-up data are analyzed, YOUNGER distinguishes confirmatory from exploratory findings in a dataset with many possible comparisons, and provides a direct test of what it means, biologically, for a person to become younger.

**Prespecification:** The statistical analysis plan will be timestamped at OSF Registries before follow-up data are analyzed.

## Introduction

The past decade has produced a rapidly expanding toolkit for measuring biological aging. First-generation DNAm clocks were trained to predict chronological age;^1,2^ second-generation clocks were trained on mortality, physiological decline or the pace of change;^3,4^ and newer measures estimate the age of individual organ systems from DNAm, plasma proteins or imaging.^5–8^ Together with clinical, cognitive, functional and digital phenotypes, these tools show that people of the same chronological age differ widely in biological age.^9,10^

Measuring differences *between* people is not the same as measuring change *within* a person. A biomarker can rank a population well and still be too noisy, because of technical error and short-term biological fluctuation, to detect a real six-month change in one individual.^11,36^ The Biomarkers of Aging Consortium has accordingly distinguished predictive validation from the reliability and responsiveness needed for intervention endpoints.^9,12^ Responsiveness has now been mapped systematically for DNAm biomarkers: across 51 longitudinal human intervention studies, epigenetic clocks differed markedly in how consistently they detected intervention effects.^13^ As these measures move from predicting outcomes to serving as endpoints for lifestyle, nutritional and pharmacological interventions, within-person measurement becomes the central methodological question for the field.

A second question is whether aging behaves as a single latent process. Organs and physiological systems age at different rates within the same person, and organ-specific ages carry distinct disease and mortality risks.^5,6,8^ In the CALERIE trial, two years of caloric restriction slowed biological aging of the metabolic and cardiovascular systems but not of the kidney.^39^ Someone may improve cardiovascular and metabolic measures while immune or musculoskeletal measures do not move. Molecular measures may change without any change in physical or cognitive function, and function may improve without detectable molecular change. A lower value on one clock is therefore not the same as becoming biologically younger.

Most existing evidence on responsiveness comes from trials that each report one or a few clocks in a few dozen to a few hundred participants,^14–16^ and almost all of it is limited to DNAm.^13^ To our knowledge, no study has measured molecular, organ-system, proteomic, cognitive, facial, functional, imaging and wearable measures of aging together, before and after interventions, in the same individuals. YOUNGER was designed to do this, and to answer three questions:

1. Which biological-aging measures change, beyond their measurement error, over approximately six months?
2. When one measure suggests improvement, do independent measures agree?
3. Does improvement occur across the body or within specific organ systems?

This paper describes the YOUNGER design, measurement battery and prespecified analysis plan before any follow-up data have been analyzed. It follows the SPIRIT recommendations for protocol reporting where they apply to a non-randomized cohort.^17^

## Methods

### Study design and setting

YOUNGER is a prospective, single-arm, within-person longitudinal cohort in which each participant serves as their own comparator (Fig. 1). There is no randomization and no study-assigned intervention. The study is embedded in the Younger biological-aging competition, hosted by NeuroAge Therapeutics with testing partners TruDiagnostic (DNAm), the Mass General Brigham FaceAge group (facial age), BrainKey (MRI brain age), Vero Bioscience (proteomic organ ages), Cosmica Biosciences (DiseaseAge), GlycanAge (IgG glycans) and Rythm Health (clinical chemistry). Competition rankings and prizes are outside the scope of this protocol (see “Separation of the study from the competition”).

**Figure 1.**
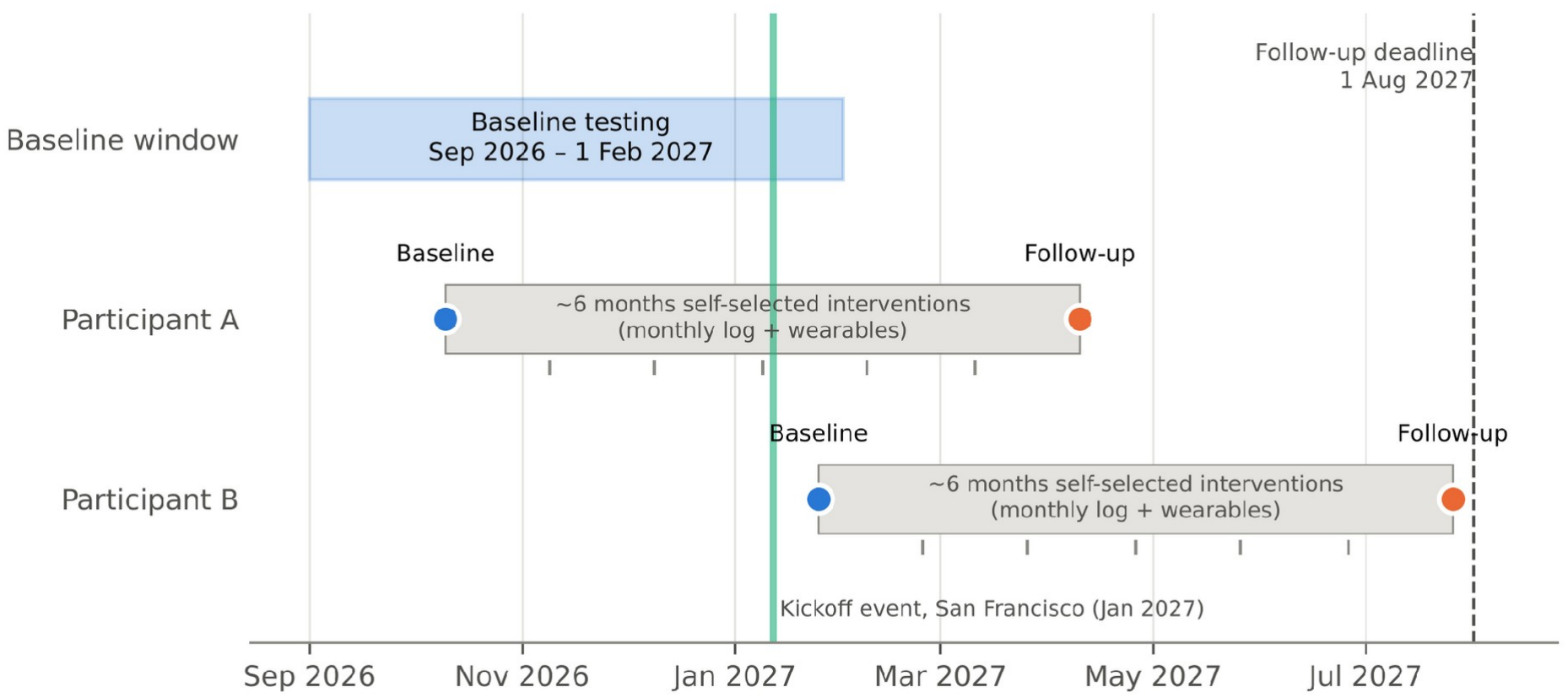
YOUNGER study design and timeline. Participants complete baseline testing between September 2026 and 1 February 2027, then spend approximately six months on self-selected health interventions, recorded in a monthly structured log (tick marks) and, where available, by wearable devices. Follow-up testing repeats the baseline battery about six months after each participant’s own baseline and must be completed by 1 August 2027 (dashed line). Two example participants with early and late baselines are shown. The green band marks the in-person kickoff event in San Francisco (January 2027).

#### Timeline

Phase 1 (baseline): September 2026 to 1 February 2027. Phase 2 (optimization): approximately six months of self-directed health change, beginning on each participant’s baseline sample date. Phase 3 (follow-up): repeat testing approximately six months after each participant’s baseline, completed no later than 1 August 2027. An in-person kickoff event is held in San Francisco in January 2027. Because baselines are staggered, follow-up intervals and calendar seasons differ between participants; both are recorded and modeled.

### Participants

#### Eligibility

Participants are adults (18 years or older) registered as Younger competitors who consent to research use of their data and can complete at-home sample collection and mobile assessments. Participants who are pregnant during the study, receiving active cancer treatment, or who have had an organ transplant remain eligible for the competition but are excluded from the primary analysis set. Blood samples collected within 14 days of an acute illness are repeated where possible and otherwise flagged.

#### Recruitment and tiers

Participants self-enrol through the competition and take part remotely or at in-person Younger events. At enrolment they choose either the standard Competitor tier or the Ultra Competitor tier (Table 1, Fig. 2). Because tier is self-selected, Ultra participants are analyzed as a distinct subgroup rather than as a random sample of the cohort. Testing availability varies by country because of shipping, laboratory and regulatory constraints. For example, Rythm Health clinical chemistry kits can be returned only from the United States, so international Ultra participants collect and return them while in the United States for the kickoff event, or omit that test. The country of each collection is recorded.

**Table 1.** YOUNGER measures by domain, platform and tier. All measures are collected at baseline and at about six months. DXA, dual-energy X-ray absorptiometry; hsCRP, high-sensitivity C-reactive protein. * DiseaseAge testing is planned for both tiers, subject to test availability; NeuroAge and Cosmica jointly allocate the 100 testing sets that Cosmica provides. The Rythm Health panel is separate and limited to the Ultra tier.

| **Domain** | **Measures** | **Platform** | **Standard** | **Ultra** |
|---|---|---|---|---|
| Epigenetic aging | GrimAge version 2,<sup>18,19</sup> DunedinPACE,<sup>4</sup> OMICmAge<sup>20</sup> | TruDiagnostic TruAge / TruHealth | Yes | Yes |
| Organ-system aging | 11 system scores (blood, brain, heart, hormone, immune, inflammation, kidney, liver, lung, metabolic, musculoskeletal) and a composite | SymphonyAge, the commercial implementation of Systems Age<sup>5</sup> | Yes | Yes |
| System-specific aging (blood) | 9 system-specific ages in years (circulatory, digestive, genitourinary, infectious, mental, metabolic, musculoskeletal, nervous and respiratory) | DiseaseAge<sup>21</sup> (Cosmica Biosciences). The 33 inputs include imputed IGF-1 and cystatin C. | Planned* | Planned* |
| Clinical chemistry | Lipids and apolipoprotein B, hsCRP, sex and thyroid hormones, cortisol, kidney and liver markers, vitamin D, ferritin, fructosamine (full list in text) | Rythm Health at-home panel | No | Yes |
| Cognition | Reaction time, forward digit span, Names and Faces, Word Pairs, Focus (attention control) | NeuroAge mobile assessment | Yes | Yes |
| Facial aging | FaceAge from standardized photographs<sup>22</sup> | FaceAge (Mass General Brigham) | Yes | Yes |
| Physical function | Grip strength (home dynamometer, three video-recorded trials per hand); five-repetition sit-to-stand time; VO<sub>2</sub> max estimated by wearable from a 6-minute walk | Remote standardized testing | Yes | Yes |
| Wearables | Activity, heart rate, heart-rate variability, recovery, sleep, circadian timing | Participant's own device | Required for VO<sub>2</sub> max; continuous data optional | Required for VO<sub>2</sub> max; continuous data optional |
| Brain structure | Brain volumes and MRI-derived brain age (two non-contrast scans)<sup>23</sup> | BrainKey | No | Yes |
| Brain aging (RNA) | Brain age from whole-blood RNA sequencing | NeuroAge | No | Yes |
| Proteomic organ aging | Plasma proteomic organ ages<sup>7,8</sup> | Vero Bioscience | No | Yes |
| Immune aging | IgG glycan profile and glycan age<sup>24</sup> | GlycanAge | No | Yes |
| Body composition | Bone density and lean and fat mass, with derived ages (two scans) | DXA | No | Yes |

**Figure 2.**
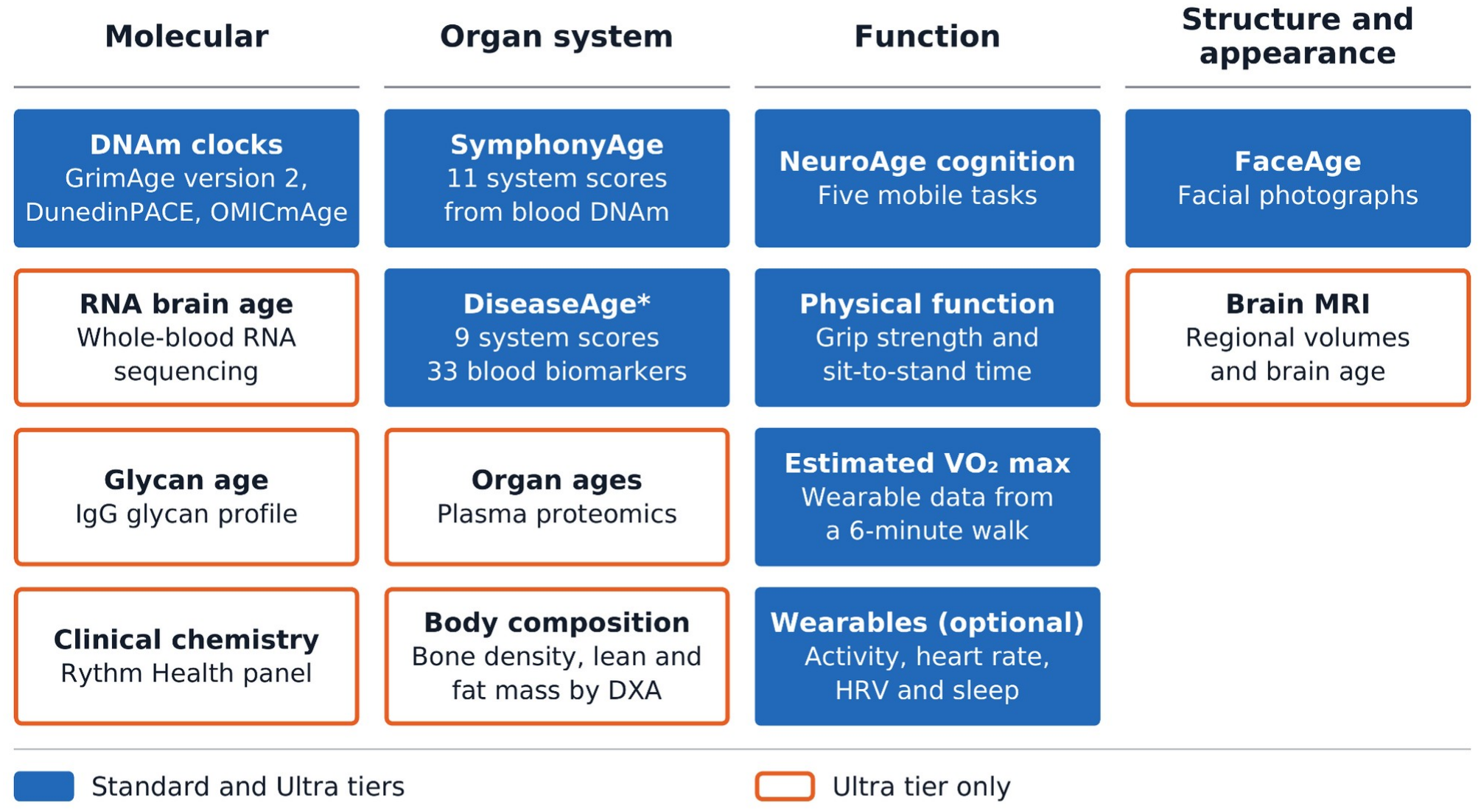
The YOUNGER multimodal measurement framework. Measures are grouped by biological scale. Filled boxes show measures planned for both tiers and outlined boxes show Ultra-only measures. Together the battery spans molecular (DNAm, RNA, glycan, clinical chemistry), organ-system (DNAm and proteomic organ ages, DXA), functional (cognition, strength, fitness, wearables) and structural or appearance-based (FaceAge, brain MRI) measures of aging in the same individuals.

#### Analysis set

Target enrolment is 500 participants in the Competitor tier and 50 in the Ultra tier. Enrolment was open when this protocol was posted, and final enrolment by tier will be reported with the results. The primary analysis set comprises participants with valid baseline and follow-up data for at least one primary endpoint.

### Ethics, consent and participant safety

NeuroAge testing is conducted under WCG IRB Protocol #20241481 (“NeuroAge Test: a multi-modal test to measure biological brain age”; sponsor, NeuroAge Therapeutics, Inc.; investigator, C. Glorioso). TruDiagnostic holds a separate IRB protocol, whose identifying details will be added in a revised version of this preprint. Consent to research use of data is obtained separately from competition registration; participants may join the competition while declining research use and may withdraw research consent at any time. Facial photographs, brain MRI and genome-wide DNAm data are potentially identifying and are stored separately from contact details under a study code. Raw images and raw methylation data are not released publicly, and participants choose whether, and under what name, their results appear on the public leaderboard.

A competition may encourage risky behaviour, such as extreme caloric restriction, unsupervised drug use or excessive training. The study does not recommend or endorse any intervention, and participant materials advise that medications be taken only under medical supervision. Serious adverse events are collected in the monthly log and at follow-up and are reported in study publications. Results are returned as research information rather than diagnoses, with guidance to discuss abnormal clinical laboratory values with a clinician.

### Participant-selected interventions

Participants may change any aspect of their health behaviour, including aerobic and resistance exercise, overall activity, sleep, diet and caloric intake, body weight, stress management, supplements, and medications prescribed or supervised by a clinician, alone or in combination. At baseline, participants record current medications, supplements and habits. During follow-up, a brief structured monthly log records what was started, stopped or changed, start dates, dose or frequency, and self-rated adherence. Wearable data, where available, provide objective measures of activity and sleep between visits.

Interventions are coded into a prespecified hierarchy: exercise (aerobic, resistance, high-intensity); diet (caloric restriction, time-restricted eating, named dietary patterns); weight change; sleep; stress and mind–body practices; supplements by class; and prescription medications by class (for example, GLP-1 receptor agonists, metformin, mTOR inhibitors, sex hormones and statins). Drug classes known to alter clinical chemistry or blood cell composition are flagged, because they can shift DNAm and clinical measures through mechanisms other than aging. Two coders apply the ontology independently, blinded to biomarker results, and resolve disagreements by consensus. Across 51 intervention studies, pharmacological and lifestyle interventions differed in how often they moved DNAm biomarkers, ^13^ so intervention class is a prespecified stratification variable.

### Measurement framework

No single measure is assumed to capture aging. Measures are organized by biological scale, from molecular to organ-system, functional and structural or appearance-based (Fig. 2). Table 1 lists each measure, its platform and the tier in which it is offered. All measures are collected at baseline and follow-up, except wearable data, which are collected continuously where available.

#### Epigenetic and organ-system aging

Participants provide blood samples using standardized TruDiagnostic collection kits. Reported measures include a mortality-trained clock (GrimAge version 2),^19^ a pace-of-aging measure trained on longitudinal physiological decline (DunedinPACE),^4^ and OMICmAge, which models a biological age derived from electronic medical records using DNAm proxies for proteomic, metabolomic and clinical measures.^20^ SymphonyAge, the commercial implementation of Systems Age, estimates biological age for 11 physiological systems from a single DNAm profile and combines them into a composite.^5^ Each participant is therefore represented by a multidimensional aging profile whose change can be analyzed system by system. Leukocyte composition is estimated from the same DNAm data.^25^

#### DiseaseAge from blood biomarkers

The original DiseaseAge models estimate cause-specific mortality risk from blood chemistry and cell counts. They express risk as an age in years for each of nine disease groups defined by the International Classification of Diseases, 10th revision (ICD-10). The models were developed in the UK Biobank and evaluated in the Health and Retirement Study.^21^ For participants selected from either tier, Cosmica Biosciences will calculate DiseaseAge from a panel of 33 blood biomarkers. At baseline and follow-up, Cosmica will impute values for insulin-like growth factor 1 (IGF-1) and cystatin C before calculating the nine scores.

#### Clinical chemistry in the Ultra tier

Ultra participants complete an at-home blood panel from Rythm Health at baseline and follow-up (two kits per participant). The panel includes total and free testosterone, estradiol, progesterone (female participants), sex hormone-binding globulin, cortisol, thyroid-stimulating hormone, free T3 and free T4 (female participants), apolipoprotein B, LDL, HDL, total and remnant cholesterol and derived ratios, triglycerides, hsCRP, vitamin D, ferritin, fructosamine, albumin, uric acid, creatinine with estimated glomerular filtration rate, alkaline phosphatase and gamma-glutamyl transferase. Fasting glucose and insulin are not available because they are not stable in at-home samples. The panel therefore does not support the blood-based PhenoAge,^3^ which additionally requires glucose, lymphocyte percentage, mean corpuscular volume, red cell distribution width and white blood cell count.

#### Cognition

The NeuroAge battery is a mobile assessment of reaction time, forward digit span, Names and Faces and Word Pairs, with a Focus task that controls for attention. Comparable tasks are used in the UK Biobank.^26^ The battery was chosen over screening tools such as the Mini-Mental State Examination and Montreal Cognitive Assessment, which have ceiling effects in healthy, high-functioning adults and are unlikely to detect subtle change.

#### Facial aging

FaceAge is a deep-learning model trained on face photographs that estimates biological age and is independently prognostic of survival in patients with cancer.^22^ Participants submit standardized photographs at baseline and follow-up.

#### Physical function

Grip strength and cardiorespiratory fitness are among the strongest functional predictors of mortality and cardiovascular disease.^27,28^ Grip strength is measured with a home dynamometer sent to each participant, three times per hand, with video recording for verification. Sit-to-stand performance is the time to complete five repetitions. VO_2_ max is estimated by the participant’s wearable device from a 6-minute walk test and submitted as a screenshot. Because these estimates depend on the device, device model is recorded and included as a covariate.

#### Ultra-tier deep phenotyping

Ultra participants additionally complete two non-contrast brain MRI (consisting of a 1.5T or 3T 3D T1, 3D T2, 3D T2 Flair) scans analyzed by BrainKey for regional volumes and brain age;^23^ a whole-blood RNA-sequencing brain-age measure from NeuroAge; plasma proteomic organ ages from Vero Bioscience, based on methods developed in the Wyss-Coray laboratory;^7,8^ IgG glycan profiling from GlycanAge;^24^ and two DXA scans for bone density and lean and fat mass. The Ultra tier thus allows DNAm-based and proteomic organ ages, imaging and clinical chemistry for the same organ systems to be compared within the same individuals over the same interval.

#### Mapping to intrinsic capacity

The battery covers the cognitive, locomotor and vitality domains of the World Health Organization’s intrinsic capacity framework.^29^ An intrinsic capacity composite is analyzed as a secondary functional endpoint.

### Competition composite score

For the leaderboard, the organizers combine biological-age measures into a single composite. Because SymphonyAge and OMICmAge are expressed in years while DunedinPACE is a rate, raw values are not averaged. Instead, each measure is converted to an age-adjusted z-score against a common reference population (an external reference cohort or the YOUNGER cohort itself), the z-scores are averaged, and the mean is rescaled as Composite biological age = chronological age + *k* × mean z-score, where *k* is a calibration constant estimated in the reference cohort. In the Ultra tier, glycan age and proteomic age are added to the same framework. The study analyzes this composite as a secondary endpoint and reports its reliability alongside the individual components. For competitors with paired results, the change in DiseaseAge from baseline to the final assessment also counts toward the competition score. NeuroAge and Cosmica will agree on its weight before the kickoff event.

### Standardized collection

Change scores are only as good as the comparability of the two visits. Participants are asked to collect each follow-up sample under the same conditions as baseline: the same time of day (within two hours), the same fasting state, no strenuous exercise in the previous 24 hours, and no acute illness, vaccination or infection in the previous 14 days. The same sample type, kit, cognitive-testing device and functional-test procedure are used at both visits. A collection form records time, fasting state, recent exercise, prior-night sleep, illness and medications. DNAm samples are processed in a single laboratory and array batch is recorded. Because baseline samples are assayed months before follow-up samples, batch is confounded with visit, and adjusting for recorded batch alone cannot separate a batch shift from real change. A bridging subset of baseline samples is therefore re-assayed alongside the follow-up samples, and the same control samples are included on every plate, so that batch effects can be estimated and removed from change scores. The number of bridging samples and the plate controls will be set with TruDiagnostic before follow-up samples are processed. If baseline samples can be stored, all baseline and follow-up samples will instead be assayed together in a single batch after follow-up. Deviations are not exclusions; they are used in sensitivity analyses.

### Technical replicate substudy

Interpreting individual change requires knowing the noise of each measure on the platform and in the population actually studied. In a planned substudy, a random subset of participants, stratified by tier, provides duplicate DNAm samples collected on the same day and processed separately, and repeats the cognitive and grip-strength tests on two days within one week. These replicates yield within-study estimates of technical and short-term variability, so that YOUNGER does not depend solely on published reliability values obtained on other platforms and in other populations.^11,36^ The size of the substudy will be set with TruDiagnostic and NeuroAge before follow-up data are analyzed.

### Endpoints

Endpoints are tiered, and are fixed before follow-up data are analyzed, to limit multiple testing.

**Primary endpoints** (change from baseline to follow-up, both tiers combined):

1. SymphonyAge (Systems Age) composite.
2. DunedinPACE.
3. NeuroAge cognitive composite.
4. FaceAge.
5. Physical-function composite: the standardized mean of grip strength, sit-to-stand time and estimated VO_2_ max, each oriented as described under “Harmonizing direction and scale”.

#### Key secondary endpoints

each of the 11 SymphonyAge organ-system scores; GrimAge version 2 and OMICmAge; the competition composite score; the intrinsic capacity composite; each functional test separately; and wearable-derived fitness and sleep measures.

#### Ultra-tier endpoints

MRI-derived brain age and regional volumes; RNA-based brain age; proteomic organ ages; glycan age; DXA-derived measures; and individual Rythm Health clinical chemistry analytes.

#### Exploratory DiseaseAge endpoints

For each of the nine systems, we will calculate the change in years from baseline to follow-up and report the number of participants with paired results by tier.

### Defining biological improvement

A lower value on one clock does not show that a person has become biologically younger, and responses reported with a single clock often do not hold when other clocks are applied to the same data.^37^ We define six nested levels of improvement, each requiring the one before it (Fig. 3). A change counts as favourable only when it exceeds that measure’s 95% minimal detectable change (MDC95; defined below) in the favourable direction. **Level 1 (biomarker):** a favourable change in at least one measure. **Level 2 (domain):** favourable changes in at least two measures within one domain (for example, two DNAm clocks), with no measure in that domain changing unfavourably. **Level 3 (organ system):** a favourable change in a SymphonyAge organ-system score supported by a favourable change in a clinical, imaging or proteomic measure of the same system where one exists. **Level 4 (functional):** a favourable change in the cognitive or physical-function composite. **Level 5 (multimodal):** favourable changes in at least three distinct modalities (molecular, functional, facial, imaging), with none changing unfavourably. **Level 6 (system-wide):** favourable changes in a majority of the 11 SymphonyAge organ-system scores together with a functional improvement. These thresholds will be finalized before follow-up data are analyzed.

**Figure 3.**
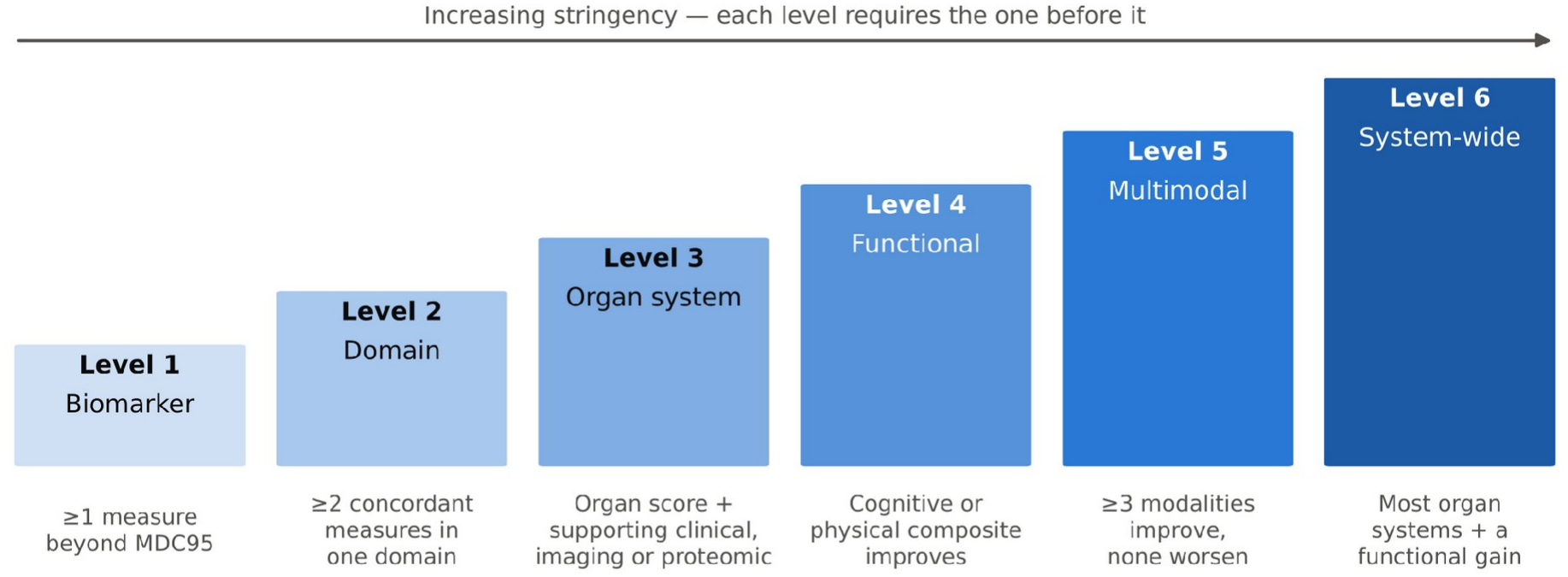
Prespecified levels of biological improvement. Levels are nested and increasingly stringent: each requires the one before it. A change counts as favourable only if it exceeds the measure’s 95% minimal detectable change (MDC95). Reporting the proportion of participants at each level, against the proportion expected from measurement error alone, distinguishes a lower number on one clock from concordant, multisystem and functional improvement.

For each level we report the proportion of participants who meet it and, as a reference, the proportion expected by chance from measurement error alone, estimated by simulation from each measure’s reliability. Because GrimAge version 2, DunedinPACE, OMICmAge and the 11 SymphonyAge scores are computed from the same DNAm array at each visit, their errors are not independent. The simulation therefore draws errors for these measures jointly, using the error covariance matrix estimated from the duplicate DNAm samples in the technical replicate substudy, and treats measures from different assays as having independent errors.

### Statistical analysis plan

#### Harmonizing direction and scale

Every measure is oriented so that a negative change indicates improvement; for example, grip strength and VO_2_ max are sign-reversed. Age-like measures are analyzed in years. For comparison across measures, change is expressed both in standardized units (change divided by the baseline standard deviation) and relative to MDC95.

#### Within-person change and responsiveness

For each measure, change is defined as follow-up minus baseline. Mean change is estimated by analysis of covariance, regressing follow-up on baseline value, chronological age, sex and follow-up interval, which adjusts for regression to the mean.^30^ We report the standardized response mean, the proportion of participants whose change exceeds MDC95 in each direction (Fig. 4a), and the variance of change relative to the variance expected from measurement error alone. Change variance clearly exceeding error variance is evidence of genuine individual differences in response.

**Figure 4.**
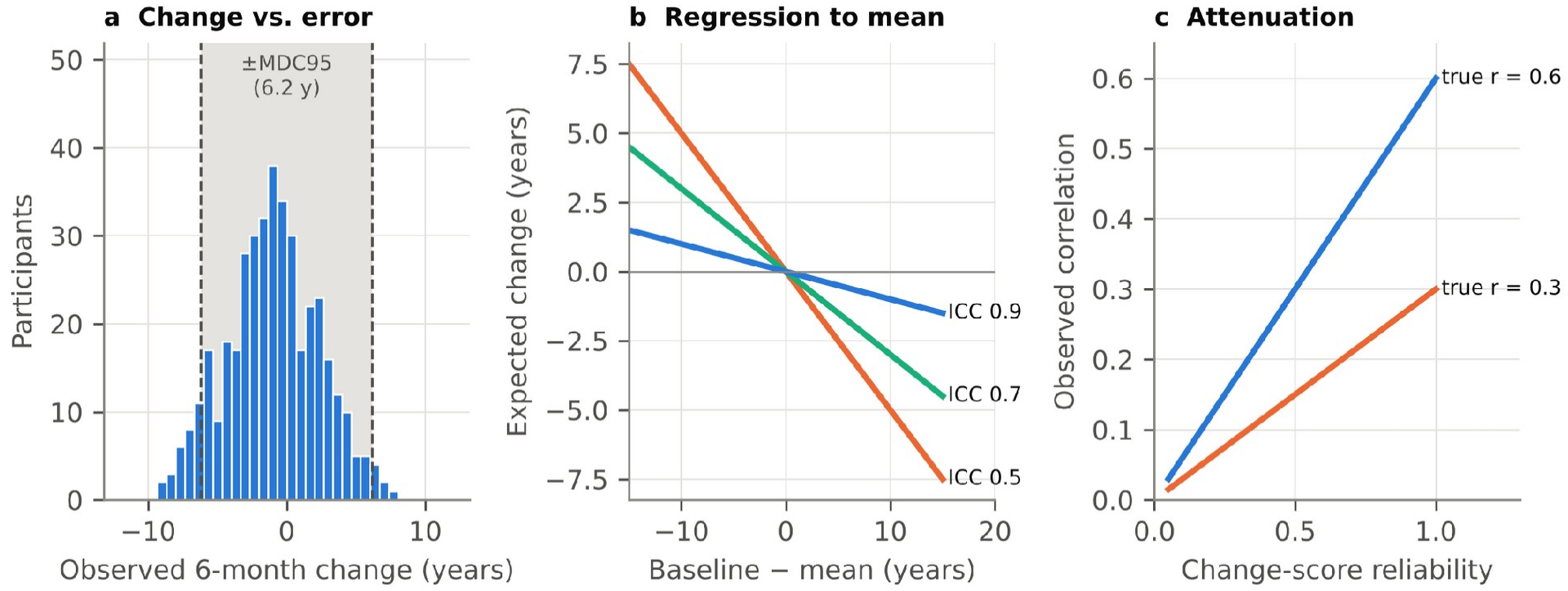
Why measurement error is built into every YOUNGER analysis. **a**, Simulated six-month change in a biological-age measure (400 participants; test–retest ICC 0.8; baseline SD 5 years; small true mean improvement). Most observed change lies within ±MDC95 (shaded), where it cannot be distinguished from measurement error in an individual. **b**, Expected change from regression to the mean alone, with no true effect, as a function of a participant’s baseline deviation from the population mean, for ICCs of 0.5, 0.7 and 0.9: participants who start biologically older appear to improve. **c**, Expected observed correlation between two change scores as a function of their reliability, for true correlations of 0.6 and 0.3: low change-score reliability makes genuinely concordant measures appear to disagree. Panel a is a simulation and panels b and c are analytic illustrations; none show YOUNGER data.

MDC95 is calculated as 1.96 × √2 × SEM, where SEM = SD × √(1 − ICC) and ICC is the intraclass correlation coefficient.^31^ ICCs come from the technical replicate substudy where available and otherwise from published test–retest data for the same platform,^11,36^ with the source reported. Measures are ranked by responsiveness only among those whose change variance exceeds error variance, and responsiveness estimates are compared with those from intervention trials curated in TranslAGE. ^13,38^

#### Regression to the mean

Competitors with extreme baseline values will tend to move toward the mean at follow-up even in the absence of real change.^30^ Under a classical measurement model, the expected change for an individual is −(1− ICC) × (baseline value − population mean), so less reliable measures produce larger spurious “improvements” in participants who start biologically older (Fig. 4b). For each measure we compare observed change with this expectation, report baseline-adjusted estimates as primary, and do not interpret an association between baseline value and raw change as evidence that biologically older participants respond more.

#### Concordance between measures

Correlations are computed between change scores for all pairs of measures. Unreliability weakens these correlations: the observed correlation equals the true correlation multiplied by the square root of the product of the two change-score reliabilities (Fig. 4c). Because six-month change scores can be unreliable even when single measurements are reliable, raw correlations near zero cannot by themselves establish disagreement between measures. We therefore report observed and disattenuated correlations with bootstrap confidence intervals, and interpret concordance only for pairs whose change-score reliability is adequate (≥0.5, to be finalized before follow-up data are analyzed). Measures derived from the same assay, such as two clocks computed from one DNAm array, share measurement error, which inflates the concordance of their changes; within-assay and cross-assay pairs are therefore reported separately, and agreement between independent measures is judged from cross-assay pairs. Correlation networks, principal components and latent-factor models are then used to test whether change is better described by one shared factor or by several partly independent dimensions.

#### Organ-system response profiles

Each participant’s change across the 11 SymphonyAge organ-system scores is treated as a vector. We test whether systems change together or separately using the within-person correlation of system changes and a factor model, then describe participants by profile (broad improvement, single-system improvement, or mixed and discordant change) using model-based clustering, with the number of clusters selected by the Bayesian information criterion and stability assessed by bootstrap. Clusters are descriptive and are not treated as validated subtypes. We will explore whether changes in the DiseaseAge and SymphonyAge metabolic scores correlate in participants with paired results for both models. In the Ultra tier, DNAm-based organ ages are compared with proteomic organ ages, DXA, imaging and clinical chemistry for the same system (for example, SymphonyAge kidney score with eGFR and proteomic kidney age; SymphonyAge brain score with MRI brain age and RNA-based brain age).

#### Intervention associations

Intervention categories with at least 20 participants are compared with participants reporting no major change, using linear models of change adjusted for baseline value, chronological age, sex, follow-up interval, season of baseline, weight change and concurrent interventions. Medication starts that directly alter measured analytes (for example, statins and lipids, or GLP-1 receptor agonists and glycemic markers and weight) are analyzed separately from lifestyle change. All such estimates are observational: they may be confounded by who chooses which intervention, by co-interventions and by reverse causation, and they are reported as signals for controlled testing.

#### Missing data and dropout

Dropout is unlikely to be random. Competitors who see little improvement, or who are disappointed by their baseline results, may be less likely to retest, which would inflate apparent improvement among completers. We compare baseline characteristics and biomarker values of completers and non-completers, and estimate change using multiple imputation that includes baseline values, tier, interim log data and wearable trends. A delta-adjusted sensitivity analysis assumes that non-completers changed less favourably than similar completers. Withdrawal and non-completion are reported by tier. For DiseaseAge, we will distinguish participants who were never allocated a test from those who missed follow-up.

#### Multiple testing

The five primary endpoints are tested with Holm correction.^32^ Secondary and Ultra-tier endpoints are controlled at a 5% false discovery rate within each family (organ systems, clinical chemistry, functional tests, imaging and proteomics).^33^ All other analyses are labelled exploratory.

#### Sample size and precision

Sample size is set by competition enrolment rather than by a power calculation, so we report the effects the study can detect (Table 2). For a paired comparison with 80% power and two-sided α = 0.05, the smallest detectable standardized mean change is approximately 2.8/√n. For correlations between change scores, the smallest detectable correlation follows from Fisher’s z transformation, before attenuation by unreliability. The Ultra tier will therefore be informative mainly about large effects and strong correlations.

**Table 2.** Minimum detectable effects at 80% power and two-sided α = 0.05, by number of participants with paired data.

| **Completers (n)** | **Detectable standardized mean change** | **Detectable correlation between changes** |
|---|---|---|
| 50 | 0.40 | 0.39 |
| 100 | 0.28 | 0.28 |
| 250 | 0.18 | 0.18 |
| 500 | 0.13 | 0.13 |

#### Other sources of error

- **Short-term biology**. Time of day, fasting, recent exercise, sleep and acute illness can shift DNAm and clinical measures;^34,35^ these are recorded on the collection form and modelled.
- **Season**. A six-month interval moves most participants across seasons, which can affect vitamin D, activity, weight and immune measures; month of baseline is modelled.
- **Blood cell composition**. Interventions and illness can shift leukocyte proportions, moving DNAm clocks without a change in underlying aging; estimated cell proportions^25^ are included in sensitivity analyses.
- **Practice effects**. Repeated cognitive and functional testing improves with practice; practice effects are estimated from the replicate substudy and from participants who report no intervention.
- **Device heterogeneity**. Wearable-estimated VO_2_ max and other digital measures differ by device; device model is recorded, and participants are asked to use the same device at both visits.
- **Competition behaviour**. Participants know their baseline results and may time follow-up collection or change behaviour just before testing; collection timing relative to the six-month date is recorded.

### Separation of the study from the competition

The competition asks who achieved the largest measured improvement. The study asks what changed biologically, how reliably, and whether independent measures agree. Rankings based on raw change in a single clock reward measurement error and regression to the mean as well as real change (Fig. 4). As a prespecified secondary analysis, we will re-rank participants using a reliability-adjusted score that shrinks each person’s observed change toward the mean in proportion to the measure’s unreliability (an empirical Bayes estimate), and report how much the top of the leaderboard changes. This analysis has no bearing on prizes. Members of the analysis team do not judge prizes, and competition outcomes are not used to select participants for analysis.

### Data management, sharing and prespecification

Data from each testing partner will be transferred to the study team under data use agreements, linked by study code and held on a secure server. Cosmica Biosciences supplies the blood biomarker values, quality-control metrics and DiseaseAge scores linked to each tested participant’s study code. Analysis code is version-controlled and released with each publication. A de-identified dataset of derived biomarker values, intervention categories and covariates, excluding raw images and raw methylation data, will be available to qualified researchers on request after the primary publication, which will state the repository and access terms, and derived DNAm biomarker results will be offered for inclusion in TranslAGE. ^38^ A detailed statistical analysis plan will be timestamped before follow-up data are released to the analysis team. Publications will label analyses as prespecified or exploratory and report any deviations from this protocol with reasons.

## Discussion

Aging-biomarker science is moving from building predictors to using them as endpoints.^9,12^ That shift requires biomarkers that measure change within a person reliably enough to show whether an aging trajectory has moved. YOUNGER tests this across an unusually broad set of measures, from blood-based DiseaseAge scores and organ ages derived from DNAm and proteomics to brain imaging, facial appearance and physical function, in the same people over the same interval. It extends responsiveness work that has so far been largely confined to DNAm and to single trials^13^ to many modalities measured simultaneously.

If several independent measures improve together in participants who make large health changes, that will support a shared, measurable biological response to health optimization. Discordance may be the more informative result. One person might improve fitness, metabolic health, cardiovascular scores and physical function with no change in a whole-body clock; another might improve a clock without any functional change. Once measurement error has been accounted for, neither pattern is a measurement failure. Both would be consistent with evidence that organ systems age partly independently,^5,6,8^ and would argue that intervention trials should choose endpoints that match the systems an intervention is expected to affect.

YOUNGER also offers practical outputs for the field: platform-specific estimates of measurement error and minimal detectable change for widely used commercial aging tests; a head-to-head longitudinal comparison of DNAm-based and proteomic organ ages against imaging and clinical chemistry; and evidence on whether a decentralized, competition-based design can generate standardized multimodal longitudinal data at scale. Its central contribution may be to move the question from “What is your biological age?” to “Which parts of your biology are aging, how fast, and which of those trajectories can actually be changed?”

### Limitations

Interventions are self-selected, often combined and variably adhered to, and people who choose a given intervention may differ from those who do not; YOUNGER cannot show that any intervention causes a change in aging. There is no untreated control group, so secular, seasonal and practice effects can be estimated only indirectly, from participants who report no change and from the replicate substudy. Observed change mixes technical error, short-term biology, regression to the mean and real change, and the analysis plan separates these only as far as the data allow. Several functional measures are collected remotely and estimated by consumer devices. The Rythm Health clinical chemistry panel lacks glucose and complete blood count measures, so blood-based PhenoAge cannot be computed from that panel. Results for DiseaseAge may depend on which participants receive testing and on the accuracy of the imputed IGF-1 and cystatin C values. Competitors are likely to be healthier and more health-motivated than the general population, so absolute response rates should not be generalized. Retesting may be selective, and the Ultra tier is self-selected, smaller and partly limited to participants who can return samples within the United States. Finally, several measures are commercial products developed by study partners or authors, a conflict of interest that the prespecified analysis plan and the governance steps described below are intended to manage.

## Conclusion

YOUNGER is a decentralized, prospective study of multimodal biological-aging responses to six months of self-directed health optimization. By fixing its questions, endpoints and analyses before follow-up data are available, and by building measurement error into every analysis, it aims to establish what measurable biological rejuvenation means and how aging biomarkers should be used in human intervention studies. The goal is not to decide who became younger, but to determine what becoming biologically younger actually means.

## Data Availability

This protocol reports no participant data. A de-identified dataset of derived biomarker values, intervention categories and covariates, excluding raw images and raw methylation data, will be available to qualified researchers on request after the primary publication, which will state the repository and access terms.

## Declarations

### Author contributions

R.S. conceived the manuscript and wrote the first draft. C.G. leads the Younger study and competition. M.C.K., R.H.M., R.Sm., E.V., O.P., T.W.-C., W.Z., N.L. and C.G. reviewed and edited the manuscript. A.S. drafted the DiseaseAge methods and disclosures. D.F. led development of the DiseaseAge models. P.C. arranged Vero Bioscience’s participation.

### Ethics approval and consent

NeuroAge testing: WCG IRB Protocol #20241481. TruDiagnostic holds a separate IRB protocol, whose identifying details will be added in a revised version of this preprint. All participants provide informed consent for research use of their data.

## Acknowledgements

The authors thank the Younger competitors and the NeuroAge Therapeutics operations team.

## Data availability

See “Data management, sharing and prespecification”.

## References

1. Horvath S. DNA methylation age of human tissues and cell types. Genome Biol. 14, R115 (2013).

2. Hannum G, et al. Genome-wide methylation profiles reveal quantitative views of human aging rates. Mol. Cell 49, 359–367 (2013).

3. Levine ME, et al. An epigenetic biomarker of aging for lifespan and healthspan. Aging 10, 573–591 (2018).

4. Belsky DW, et al. DunedinPACE, a DNA methylation biomarker of the pace of aging. eLife 11, e73420 (2022).

5. Sehgal R, Markov Y, Qin C, et al. Systems Age: a single blood methylation test to quantify aging heterogeneity across 11 physiological systems. Nat. Aging 5, 1880–1896 (2025).

6. Tian YE, Cropley V, Maier AB, Lautenschlager NT, Breakspear M, Zalesky A. Heterogeneous aging across multiple organ systems and prediction of chronic disease and mortality. Nat. Med. 29, 1221–1231 (2023).

7. Oh HS-H, et al. Organ aging signatures in the plasma proteome track health and disease. Nature 624, 164–172 (2023).

8. Oh HS-H, Le Guen Y, Rappoport N, et al. Plasma proteomics links brain and immune system aging with healthspan and longevity. Nat. Med. 31, 2703–2711 (2025).

9. Moqri M, Herzog C, Poganik JR, et al. Biomarkers of aging for the identification and evaluation of longevity interventions. Cell 186, 3758–3775 (2023).

10. Ferrucci L, et al. Measuring biological aging in humans: a quest. Aging Cell 19, e13080 (2020).

11. Higgins-Chen AT, et al. A computational solution for bolstering reliability of epigenetic clocks: implications for clinical trials and longitudinal tracking. Nat. Aging 2, 644–661 (2022).

12. Moqri M, et al. Validation of biomarkers of aging. Nat. Med. 30, 360–372 (2024).

13. Sehgal R, Borrus D, Armstrong JF, et al. Responsiveness of epigenetic aging biomarkers to longevity interventions in humans. Nat. Med. 32, 3477–3490 (2026).

14. Waziry R, et al. Effect of long-term caloric restriction on DNA methylation measures of biological aging in healthy adults from the CALERIE trial. Nat. Aging 3, 248–257 (2023).

15. Bischoff-Ferrari HA, et al. Individual and additive effects of vitamin D, omega-3 and exercise on DNA methylation clocks of biological aging in older adults from the DO-HEALTH trial. Nat. Aging 5, 376–385 (2025).

16. Fitzgerald KN, et al. Potential reversal of epigenetic age using a diet and lifestyle intervention: a pilot randomized clinical trial. Aging 13, 9419–9432 (2021).

17. Chan A-W, Boutron I, Hopewell S, et al. SPIRIT 2025 statement: updated guideline for protocols of randomized trials. Nat. Med. 31, 1784–1792 (2025).

18. Lu AT, et al. DNA methylation GrimAge strongly predicts lifespan and healthspan. Aging 11, 303–327 (2019).

19. Lu AT, et al. DNA methylation GrimAge version 2. Aging 14, 9484–9549 (2022).

20. Chen Q, Dwaraka VB, Carreras-Gallo N, et al. OMICmAge quantifies biological age by integrating multiomics with electronic medical records. Nat. Aging 6, 722–737 (2026).

21. Fuentealba M, Arpawong TE, Schneider K, Crimmins EM, Furman D. Blood omics models for system-specific mortality risk estimation. bioRxiv (2024). 10.1101/2024.11.27.625723

22. Bontempi D, Zalay O, et al. FaceAge, a deep learning system to estimate biological age from face photographs to improve prognostication: a model development and validation study. Lancet Digit. Health 7, 100870 (2025).

23. Cole JH, Franke K. Predicting age using neuroimaging: innovative brain ageing biomarkers. Trends Neurosci. 40, 681–690 (2017).

24. Krištić J, et al. Glycans are a novel biomarker of chronological and biological ages. J. Gerontol. A Biol. Sci. Med. Sci. 69, 779–789 (2014).

25. Houseman EA, et al. DNA methylation arrays as surrogate measures of cell mixture distribution. BMC Bioinformatics 13, 86 (2012).

26. Fawns-Ritchie C, Deary IJ. Reliability and validity of the UK Biobank cognitive tests. PLoS ONE 15, e0231627 (2020).

27. Leong DP, et al. Prognostic value of grip strength: findings from the Prospective Urban Rural Epidemiology (PURE) study. Lancet 386, 266–273 (2015).

28. Ross R, et al. Importance of assessing cardiorespiratory fitness in clinical practice: a case for fitness as a clinical vital sign. Circulation 134, e653–e699 (2016).

29. Cesari M, et al. Evidence for the domains supporting the construct of intrinsic capacity. J. Gerontol. A Biol. Sci. Med. Sci. 73, 1653–1660 (2018).

30. Barnett AG, van der Pols JC, Dobson AJ. Regression to the mean: what it is and how to deal with it. Int. J. Epidemiol. 34, 215–220 (2005).

31. de Vet HCW, Terwee CB, Mokkink LB, Knol DL. Measurement in Medicine: A Practical Guide (Cambridge University Press, 2011).

32. Holm S. A simple sequentially rejective multiple test procedure. Scand. J. Stat. 6, 65–70 (1979).

33. Benjamini Y, Hochberg Y. Controlling the false discovery rate: a practical and powerful approach to multiple testing. J. R. Stat. Soc. B 57, 289–300 (1995).

34. Koncevičius K, Nair A, Šveikauskaitė A, et al. Epigenetic age oscillates during the day. Aging Cell 23, e14170 (2024).

35. Poganik JR, Zhang B, Baht GS, et al. Biological age is increased by stress and restored upon recovery. Cell Metab. 35, 807–820 (2023).

36. Sehgal R, Borrus DS, Gonzalez J, Markov Y, Higgins-Chen A. Biological versus technical reliability of epigenetic clocks and implications for disease prognosis and intervention response. Aging Cell 25, e70635 (2026).

37. Borrus DS, Sehgal R, Armstrong JF, et al. When to trust epigenetic clocks: avoiding false positives in aging interventions. Aging Cell 25, e70756 (2026).

38. Borrus DS, Sehgal R, Armstrong JF, et al. TranslAGE: a comprehensive platform for systematic validation of epigenetic aging biomarkers. Preprint at bioRxiv 10.1101/2025.10.16.682960 (2025).

39. Li Y, Xu X, Sehgal R, et al. Effect of caloric restriction on organ-specific biological aging in a randomized clinical trial. Clin. Nutr. 60, 106625 (2026).

